# Simple linear models match automated machine learning and a tabular foundation model for detecting cognitive impairment from routine clinical data

**DOI:** 10.64898/2026.12.09.26370043

**Authors:** Maria Cobo-Arróniz, James H. Cole, Douglas M.J. Wyllie, Robert Leech, Maitrei Kohli

## Abstract

**Background:** Automated machine learning and tabular foundation models are increasingly used for clinical prediction, but it is unclear whether they improve on simple models for detecting cognitive impairment from routine clinical data.

**Methods:** We studied 3,014 adults aged 60 years or older from the National Health and Nutrition Examination Survey (2011–2014). Cognitive impairment was defined as a Digit Symbol Substitution Test score below 44, and 41 demographic, socioeconomic, anthropometric and laboratory variables were used as predictors. We compared AutoML-Multiverse, which searches thousands of machine learning pipelines, the tabular foundation model TabPFN, 12 default classifiers and a stacked ensemble of default classifiers across 100 resampling runs with identical train/test splits. We also examined pipeline selection, error overlap and feature importance with Shapley additive explanations.

**Results:** Balanced accuracy was practically identical for TabPFN (0.763), logistic regression (0.761), a linear support vector machine (0.760) and AutoML-Multiverse (0.759); none of these differences was significant with a corrected resampled *t*-test. AutoML-Multiverse selected a linear classifier in 94% of runs and never formed an ensemble of more than one model. AutoML-Multiverse, the linear support vector machine and TabPFN shared 72% of their errors and relied on the same main predictors: education, age, race and ethnicity, poverty-to-income ratio and sex.

**Conclusion:** Simple linear models matched a tabular foundation model, and automated machine learning selected such models without an a priori choice of algorithm. The dominance of sociodemographic predictors suggests that the outcome reflects educational and social factors as well as cognition, with implications for fair screening.

## 1 Introduction

Dementia affects tens of millions of people worldwide, and a large proportion of cognitive impairment remains undetected in routine care (Livingston et al., 2024). Earlier identification would allow timely assessment and support, but cognitive testing is not performed routinely in most health systems. One proposed alternative is to identify people at risk from data that are already collected: demographic and socioeconomic information, anthropometry and standard blood tests. Using the National Health and Nutrition Examination Survey (NHANES), Chen et al. (2026) recently developed an interpretable machine learning model that detects cognitive impairment, defined by the Digit Symbol Substitution Test (DSST), from routinely collected clinical variables. They compared twelve machine learning algorithms, selected the one that generalised best (a support vector machine) and validated it externally in an earlier NHANES cycle. Reporting a single selected model, however, cannot show how much the conclusions depend on the choice of algorithm, and performance estimates are uncertain statistics that can vary substantially across data samples and settings, yet models are often compared on point estimates alone (Cabitza et al., 2026). Here we use the same data source and outcome definition to ask a different question: whether the choice of modelling approach matters, and whether approaches of very different complexity misclassify the same participants and rely on the same predictors.

For data of this kind, two families of methods are increasingly used as alternatives to choosing a single algorithm a priori. Automated machine learning (AutoML) systematically searches a large space of preprocessing steps, algorithms and hyperparameters, and can combine the best candidates into ensembles (Feurer et al., 2015); instead of relying on the analyst’s choice of model, it selects among many candidate pipelines in a data-driven way. Tabular foundation models, such as TabPFN, are pre-trained on millions of synthetic datasets and make predictions on a new dataset through in-context learning, without updating the model’s weights, and outperform tuned gradient-boosted trees on many small benchmark datasets (Hollmann et al., 2025). Both approaches add computational cost, but whereas the model selected by AutoML can be simple and interpretable, foundation models are harder to inspect. In clinical prediction, a systematic review found no performance benefit of machine learning over logistic regression (Christodoulou et al., 2019). Whether these newer approaches change that conclusion for cognitive impairment screening remains unclear.

Predictive accuracy is also not the only consideration. Models with practically the same accuracy can make different predictions for individual patients and rely on different variables, a phenomenon known as the Rashomon effect or predictive multiplicity (Breiman, 2001; Marx et al., 2020). In a clinical setting, it matters which people a model fails to identify and which variables drive its predictions, not only how many errors it makes. AutoML-Multiverse (Kohli et al., 2026), which builds on the guided multiverse approach of Dafflon et al. (2022), was developed to make this analytic variability explicit: it explores a latent space of thousands of machine learning pipelines and records which pipelines are selected and how stable they are across repeated analyses.

In this Brief Research Report we compare AutoML-Multiverse, the tabular foundation model TabPFN and a set of default machine learning classifiers for detecting DSST-defined cognitive impairment from routine clinical data in 3,014 older adults from NHANES. Across 100 resampling runs with identical train/test splits for all models, we assess (i) predictive performance, (ii) which pipelines AutoML-Multiverse selects and whether it forms ensembles, (iii) whether the models misclassify the same participants and (iv) whether they rely on the same features.

## 2 Materials and Methods

### 2.1 Data and participants

We used data from two consecutive cycles (2011–2012 and 2013–2014) of the National Health and Nutrition Examination Survey (NHANES), a cross-sectional survey of the non-institutionalised population of the United States conducted by the National Center for Health Statistics (NCHS) (Centers for Disease Control and Prevention, National Center for Health Statistics, 2014). Following Chen et al. (2026), we included participants aged 60 years or older (*n* = 3,632) with a valid score on the Digit Symbol Substitution Test (DSST), which gave a final sample of 3,014 participants (618 excluded for missing DSST). NHANES protocols were approved by the NCHS Research Ethics Review Board and all participants provided written informed consent. This secondary analysis of publicly available, de-identified data did not require additional ethical approval.

As predictors we used 41 routinely collected variables: demographic and socioeconomic information (age, sex, race and ethnicity, education and family poverty-to-income ratio), body mass index, 11 complete blood count measures, 18 measures from the standard biochemistry panel, glycated haemoglobin, high-density lipoprotein cholesterol and total cholesterol (full list in Supplementary Table S1). Race and ethnicity were recorded in five NHANES categories (Mexican American, other Hispanic, non-Hispanic White, non-Hispanic Black, and other race including multiracial) and one-hot encoded with non-Hispanic White, the largest group, as the reference. Education was coded in five ordered levels; answers recorded as “refused” or “don’t know” (*n* = 3) were set to missing. Variables with more than 40% missing values, a commonly used threshold for very large proportions of missing data (Jakobsen et al., 2017), were excluded (triglycerides, 53%; vitamin B12, 57%). To limit redundancy among predictors, we also excluded four measures that are derived from, or duplicate, other variables: serum osmolality (calculated from sodium, glucose and urea nitrogen), globulin (total protein minus albumin), total cholesterol from the biochemistry panel (also measured in the lipid panel) and haematocrit (closely determined by haemoglobin and red cell indices). The remaining variables had at most 8.5% missing values (poverty-to-income ratio), so any threshold between 9% and 53% would have excluded the same two variables; these values were imputed within each resampling run (Section 2.3).

### 2.2 Cognitive outcome measure

Following Chen et al. (2026), cognitive impairment was defined as a DSST score below 44. Chen et al. (2026) derived this threshold as the DSST score corresponding to the lowest quartile of three other NHANES cognitive tests (immediate and delayed word recall and animal fluency), so that a single threshold could be applied across survey cycles. Because this outcome is based on a single cognitive test rather than a clinical diagnosis, we refer to it as DSST-defined cognitive impairment: it identifies older adults with low performance on the test and does not correspond to clinically diagnosed mild cognitive impairment or dementia. With this threshold, 1,394 participants (46.3%) were classified as impaired and 1,620 (53.7%) as unimpaired. To avoid circularity, the DSST score itself was not used as a predictor.

### 2.3 Evaluation protocol

All models were evaluated on the same 100 resampling runs. In each run *r*, the data were split into a training-plus-validation set (75%) and a held-out test set (25%, 754 participants), stratified by outcome and using *r* as the random seed, following the evaluation protocol of the original AutoML-Multiverse study (Kohli et al., 2026). The training-plus-validation set was further split 80/20 into a training and a validation partition, as in the original AutoML-Multiverse implementation, which uses this partition internally (Section 2.4). We imputed missing values with the median and standardised all variables; we fitted both steps only on the training partition and then applied them to the remaining data, so no information from the test set was used, avoiding data leakage and ensuring all models received identical inputs. These steps were fitted once, before any internal cross-validation, so the internal cross-validation folds used for model selection by AutoML-Multiverse and by the stacked ensemble of default models shared the same preprocessing parameters. While this could lead to minor inflation of the internal performance estimates used for model selection, importantly, the held-out test data were not used at any stage of preprocessing or model selection. As a result, the preprocessing steps within the AutoML-Multiverse pipelines, which were refitted within each internal cross-validation fold, operated on already preprocessed data, so the search effectively varied the classifier, its hyperparameters and the optional feature-selection or dimensionality-reduction step. Every model was trained on the full training-plus-validation set and evaluated on the held-out test set.

The primary performance metric was balanced accuracy (the mean of sensitivity and specificity), summarised as mean ± standard deviation (SD) across the 100 runs. Each model was compared with AutoML-Multiverse using the paired differences in balanced accuracy across the *k* = 100 runs. Because the training and test sets of different runs overlap, the runs are not independent: in a standard paired *t*-test the variance of the mean difference shrinks as 1*/k*, so *p*-values would decrease simply by adding more runs. We therefore used the corrected resampled *t*-test of Nadeau and Bengio (2003) as the primary test (two-sided, *α* = 0.05, 99 degrees of freedom), which multiplies this variance by (1*/k* + *n*_test_*/n*_train_), where *n*_test_ = 754 and *n*_train_ = 2,260 are the numbers of participants in the test and training sets; the second term does not decrease with the number of runs. We report the Wilcoxon signed-rank test, which has no such correction, as a secondary analysis. Because each of the 16 models was compared with AutoML-Multiverse, *p*-values from both tests were adjusted for multiple comparisons with the Holm method. To compare error patterns, we pooled the test-set predictions over the 100 runs to build confusion matrices, and counted for each test prediction how many of three representative models (AutoML-Multiverse, a linear support vector machine and TabPFN) misclassified the participant.

### 2.4 Models

#### AutoML-Multiverse

AutoML-Multiverse (Kohli et al., 2026), which extends the guided multiverse approach developed for neuroimaging analyses (Dafflon et al., 2022) to machine learning pipelines, searches a pre-defined space of 18,824 scikit-learn pipelines (Pedregosa et al., 2011) (20,000 generated pipelines, after removing 1,176 flagged as invalid in the original implementation), each combining imputation, scaling and encoding, optional dimensionality reduction or feature selection, and a classifier with its hyperparameters. The pipelines are embedded in a four-dimensional latent space obtained by multidimensional scaling, and the space is explored with Bayesian optimisation: a Gaussian-process surrogate (Matérn kernel with *ν* = 0.5 plus a white-noise kernel) and an upper-confidence-bound acquisition function (exploitation parameter 0.75), warm-started from ten pipelines selected from prior meta-data. Points proposed in the latent space are mapped to the nearest existing pipelines, which are evaluated by five-fold cross-validated accuracy on the training partition, as in the original implementation. Each run had a search budget of 600 s, with a limit of 300 s per pipeline, as in the original implementation, to keep the computational cost of 100 runs manageable.

The best pipelines found by the search are then considered for combination into an ensemble. Candidates for the ensemble are re-evaluated by five-fold cross-validated balanced accuracy on the training-plus-validation set and the best one is selected. The remaining candidates are considered in decreasing order of performance: a candidate is discarded if its cross-validated predictions differ from those of the last model added in 2% of participants or fewer (Hamming distance), and is otherwise kept only if stacking it with the current ensemble (Gaussian naive Bayes meta-learner trained on the base models’ predictions together with the original features) improves cross-validated balanced accuracy by more than 1%. The process stops after 20 consecutive candidates without improvement. We report two outputs: (i) the best individual pipeline, our primary AutoML result, and (ii) the stacked ensemble. Because the pipeline returned by the search is fitted within one cross-validation fold of the training partition (about 48% of the data), we refitted it, with identical hyperparameters, on the training-plus-validation set, so that it was trained on the same data as all other models.

#### Tabular foundation model

TabPFN (Hollmann et al., 2025) is a transformer pre-trained on synthetic tabular datasets that makes predictions on a new dataset through in-context learning, without dataset-specific training or hyperparameter tuning. We used model version 3.5 (Prior Labs Team, 2026) through the tabpfn Python package (version 10.2.0) with default settings, under which predictions are averaged over eight estimators, each applied to a different permutation of the dataset. The model was run locally on a GPU, with the run index as random seed.

#### Baselines

We trained 12 classifiers with default hyperparameters from scikit-learn (version 1.6.1) and XGBoost (Chen and Guestrin, 2016): logistic regression, linear support vector machine (LinearSVC), support vector machine with radial basis function kernel, *k*-nearest neighbours, Gaussian naive Bayes, decision tree, random forest, extra trees, gradient boosting, AdaBoost, multilayer perceptron and XGBoost. The maximum number of iterations was increased where needed for convergence. We also trained a stacked ensemble of four of these models (LinearSVC, logistic regression, gradient boosting and random forest) with a logistic-regression meta-learner and five-fold internal cross-validation. LinearSVC, the best default model in preliminary analyses, was used as the reference simple model in the error and feature-importance analyses; logistic regression performed equivalently (Section 3.1).

### 2.5 Feature importance

We estimated feature importance with Shapley additive explanations (SHAP) (Lundberg and Lee, 2017), using the model-agnostic permutation explainer so that the three models were explained in the same way. We analysed three runs (runs 2, 3 and 4), the first three in which AutoML-Multiverse selected logistic regression, its most frequently selected classifier. In each run we explained the same 100 randomly selected test participants for all three models, with the same 50 training participants as background data and up to 500 model evaluations per participant. We explained the decision function of the linear models and the predicted probability of impairment for TabPFN. Because these outputs are on different scales, importance was expressed as each feature’s share of the model’s total mean absolute SHAP value in that run. The SHAP values of the four race and ethnicity indicator variables were summed for each participant, which SHAP’s additivity allows, so that race and ethnicity was assessed as a single variable. Agreement between models was quantified with the Spearman rank correlation of feature importances and the overlap of their ten most important features.

### 2.6 Software

AutoML-Multiverse was run on a high-performance computing cluster with Python 3.8 and scikit-learn 0.23.2, the environment of the original implementation. The baselines and TabPFN were run in Google Colaboratory with an NVIDIA T4 GPU. SHAP values of the AutoML pipelines were computed on the cluster with shap 0.41.0 and those of the other models in Colaboratory with shap 0.54.1. Code is available at https://github.com/ucl-autoML/AutoML.

## 3 Results

### 3.1 Predictive performance

The five best-performing approaches were practically indistinguishable (Figure 1; full results in Supplementary Table S2). TabPFN reached a balanced accuracy of 0.763 *±* 0.013, the stacked ensemble of default models 0.761*±*0.013, logistic regression 0.761*±*0.013, LinearSVC 0.760*±*0.013 and the best AutoML-Multiverse pipeline 0.759 *±* 0.014. The largest difference in this group, between TabPFN and AutoML-Multiverse, was 0.004, a third of the variation across runs, and was not significant with the corrected resampled *t*-test (Holm-adjusted *p* = 1.00; TabPFN had numerically higher balanced accuracy in 62 of 100 runs). The Wilcoxon signed-rank test, which does not account for the dependence between runs, did detect this difference, even after Holm correction. Logistic regression, LinearSVC and the stacked ensemble of default models did not differ from AutoML-Multiverse (adjusted *p* = 1.00).

**Figure 1:**
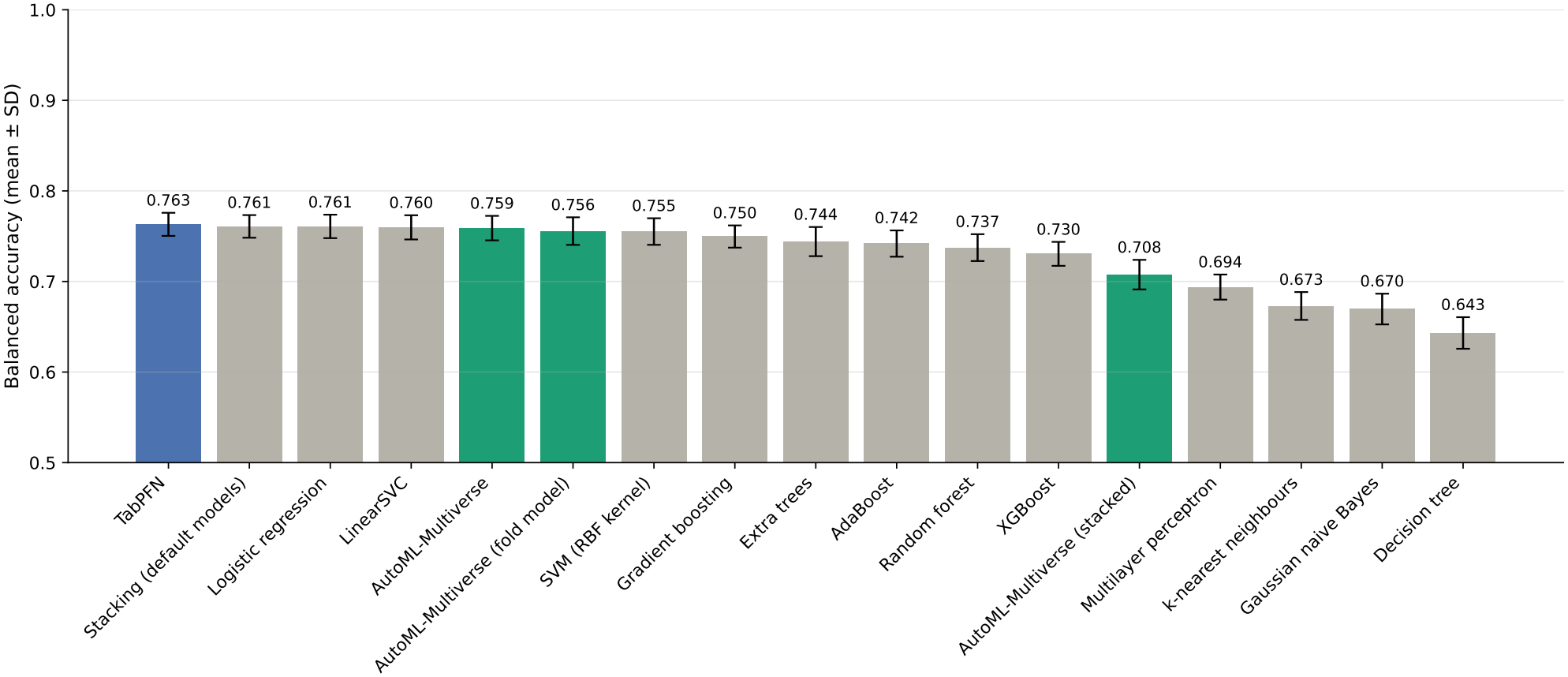
Balanced accuracy (mean ± SD over 100 resampling runs with identical train/test splits for all models) of AutoML-Multiverse (green; best individual pipeline refitted on the training-plus-validation set, pipeline fitted within a cross-validation fold, and stacked ensemble), TabPFN (blue) and default scikit-learn and XGBoost classifiers (grey). The stacked ensemble of AutoML-Multiverse is based on 99 runs because the stacked prediction failed in one run.

Tree-based ensembles had lower mean balanced accuracy than AutoML-Multiverse: gradient boosting 0.750 ± 0.012, extra trees 0.744 ± 0.016, AdaBoost 0.742 ± 0.015, random forest 0.737 ± 0.015 and XGBoost 0.730 ± 0.013. After correction for multiple comparisons, only the difference with XGBoost was significant (adjusted *p* = 0.006); the differences with AdaBoost (*p* = 0.056), random forest (*p* = 0.063), extra trees (*p* = 0.36) and gradient boosting (*p* = 1.00) were not. The multilayer perceptron, *k*-nearest neighbours, Gaussian naive Bayes and the decision tree performed worst (0.643 to 0.694; all adjusted *p <* 0.001).

### 3.2 Pipelines selected by AutoML-Multiverse

AutoML-Multiverse selected a linear classifier in 94 of 100 runs: logistic regression in 70, LinearSVC in 18 and ridge regression in 6 (Figure 2). The remaining six runs selected a radial-basis-function support vector machine (2), *k*-nearest neighbours (2), AdaBoost (1) and random forest (1). In all 100 runs the ensemble procedure retained a single pipeline, because no candidate improved cross-validated performance by the required margin. Stacking this single pipeline with the Gaussian naive Bayes meta-learner reduced balanced accuracy to 0.708 ± 0.016 (*p <* 0.001 against the individual pipeline; the stacked prediction failed in one run). Likewise, the stacked ensemble of default models did not improve on logistic regression alone (0.761 in both cases).

**Figure 2:**
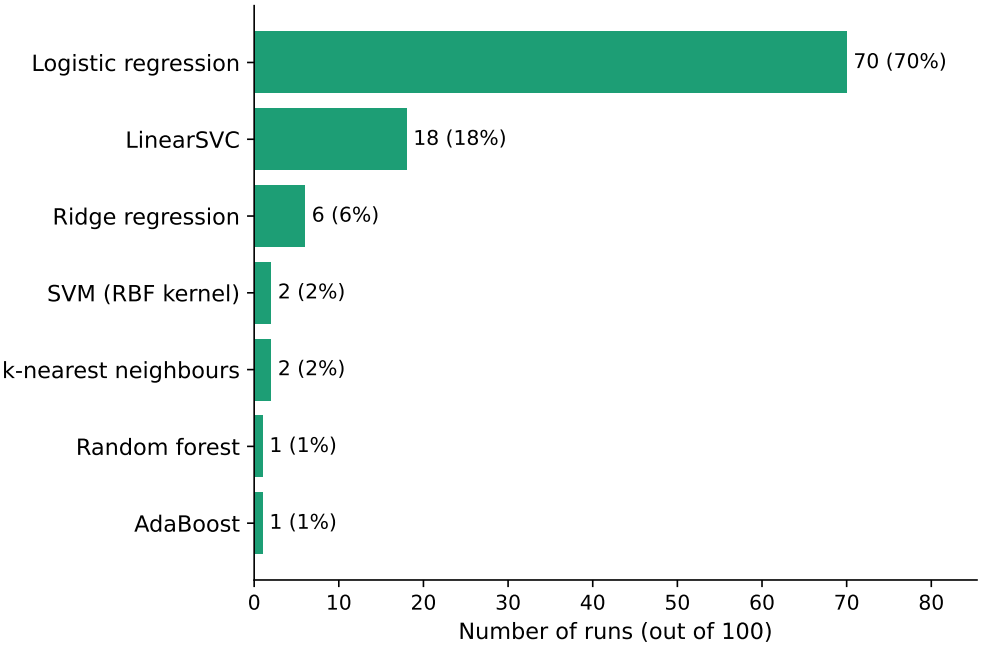
Classifier of the pipeline selected by AutoML-Multiverse in each of the 100 resampling runs.

### 3.3 Error patterns

The confusion matrices of AutoML-Multiverse, LinearSVC and TabPFN, pooled over 75,400 test predictions, were very similar (Figure 3A). Specificity was 0.79, 0.79 and 0.80, and sensitivity 0.73, 0.73 and 0.72, respectively; TabPFN produced slightly fewer false positives (8,018 vs. 8,467 and 8,433) and slightly more false negatives (9,628 vs. 9,531 and 9,502). Within each run, the three models largely misclassified the same participants (Figure 3B). Across the 75,400 pooled test predictions, in which each participant appeared on average 25 times, all three models were correct for 72.5% of predictions and all three were wrong for 19.9%, while only 7.7% were misclassified by one or two models. Thus, 72.3% of all misclassified predictions were shared by the three models. Because these counts pool predictions across runs, they describe agreement between models within the same test sets, rather than whether the same individuals were consistently misclassified across runs.

**Figure 3:**
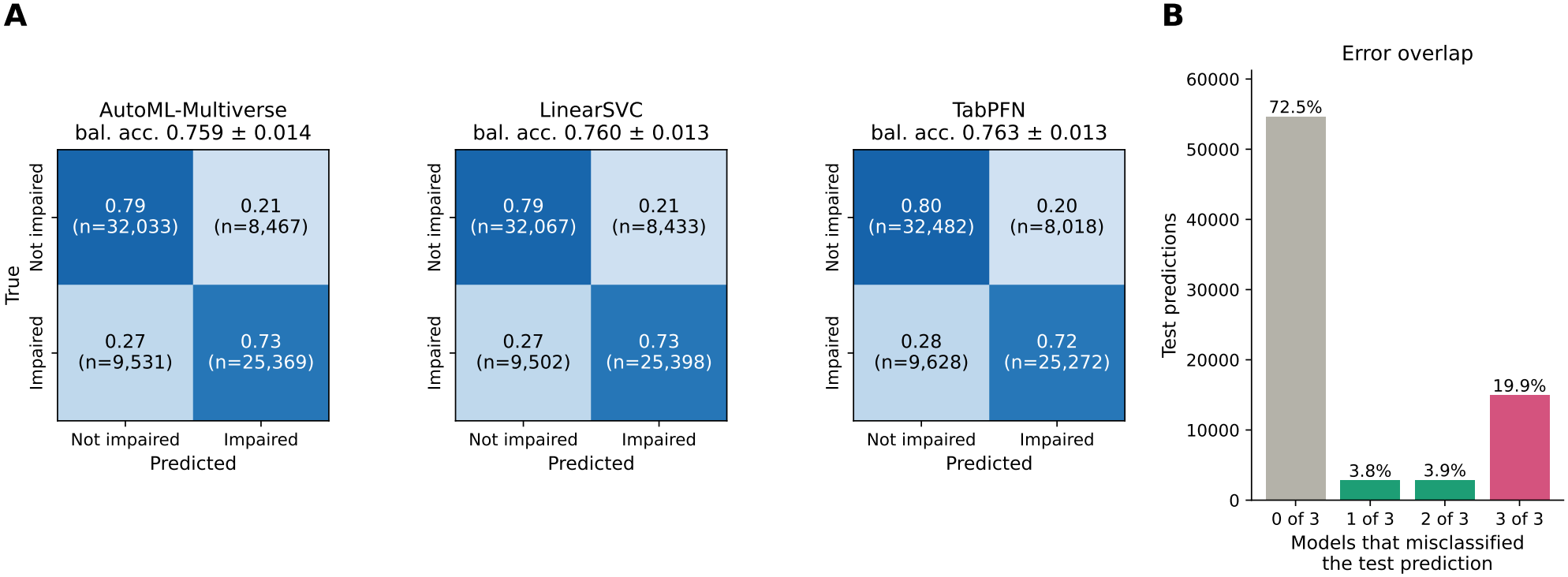
**(A)** Confusion matrices of AutoML-Multiverse, LinearSVC and TabPFN, pooled over the test sets of the 100 resampling runs and normalised by row (true class); cell counts are shown in brackets. **(B)** Number of the three models that misclassified each test prediction.

### 3.4 Feature importance

The three models relied on the same sociodemographic variables (Figure 4). Education, age, race and ethnicity, poverty-to-income ratio and sex were the five most important features for AutoML-Multiverse and TabPFN, and were all among the eight most important for LinearSVC. Together they accounted for 50%, 43% and 66% of the total importance of AutoML-Multiverse, LinearSVC and TabPFN, respectively. Feature rankings agreed strongly between AutoML-Multiverse and LinearSVC (Spearman *ρ* = 0.86; 9 of the 10 most important features shared), and moderately between TabPFN and AutoML-Multiverse (*ρ* = 0.75; 6 of 10) and between TabPFN and LinearSVC (*ρ* = 0.68; 5 of 10). The main difference concerned the red cell indices: haemoglobin, red blood cell count and mean corpuscular volume, which are correlated with one another, contributed noticeably to the linear models, particularly LinearSVC, but almost not at all to TabPFN.

**Figure 4:**
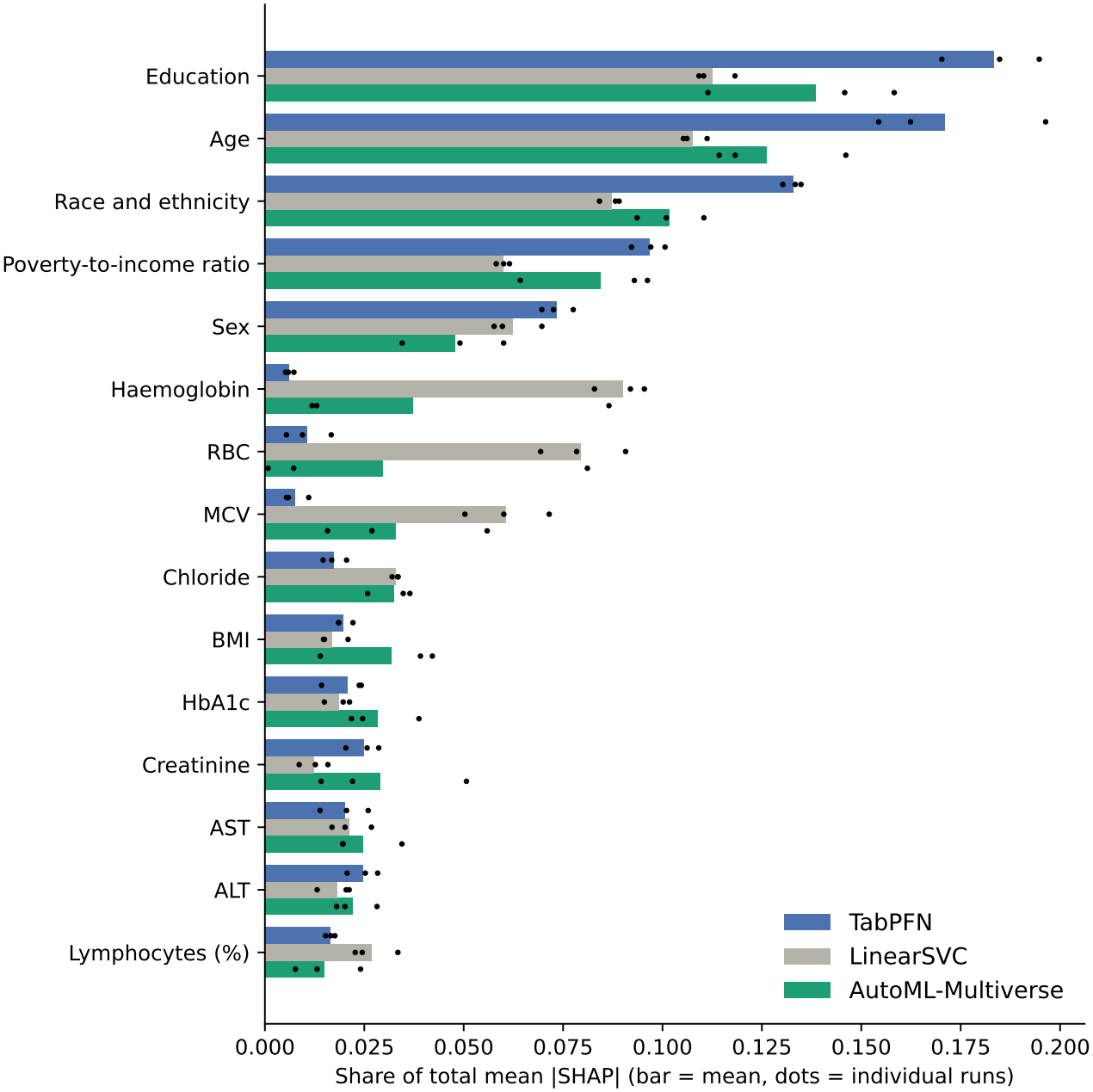
SHAP feature importance of AutoML-Multiverse (selected pipeline: logistic regression), LinearSVC and TabPFN, computed with the permutation explainer on the same 100 test participants and background data in three resampling runs. Importance is the feature’s share of the model’s total mean absolute SHAP value; bars show the mean over runs and dots the individual runs. Race and ethnicity combines the four one-hot encoded indicator variables. The 15 features with the highest average importance are shown. ALT, alanine aminotransferase; AST, aspartate aminotransferase; BMI, body mass index; HbA1c, glycated haemoglobin; MCV, mean corpuscular volume; RBC, red blood cell count.

## 4 Discussion

In 3,014 older adults from NHANES, an AutoML search over thousands of pipelines, a tabular foundation model and a default logistic regression detected DSST-defined cognitive impairment with practically the same balanced accuracy (0.759 to 0.763). In the error and feature-importance analyses, AutoML-Multiverse, TabPFN and a linear support vector machine also largely misclassified the same participants within each test set and relied on the same core sociodemographic variables. For this task, increasing model complexity did not translate into better or different predictions.

These results agree with the systematic review of Christodoulou et al. (2019). Although its search space contains many non-linear models, AutoML-Multiverse selected a linear classifier in 94% of runs, whereas tree-based ensembles, which are often the strongest models for tabular data (Grinsztajn et al., 2022), performed worse on average, significantly so for XGBoost; with these routine variables and this sample size, more complex models offered no additional predictive advantage. This illustrates a strength of AutoML: without the model being specified a priori, the search arrived, in most runs, at a simple model that matched the best baselines, whereas an analyst choosing a single plausible algorithm, such as XGBoost or random forest, could have obtained lower performance. Since no algorithm is best for every dataset, such a data-driven search can reduce the influence of researcher choices without compromising performance or interpretability. Ensembles did not help either: AutoML-Multiverse never retained more than one pipeline, and a stacked ensemble of four default models performed no better than logistic regression alone, suggesting that the candidate models were too similar for combination to add information.

TabPFN achieved the highest mean balanced accuracy, but its advantage over AutoML-Multiverse (0.004) was small compared with the variation between runs and was not significant once the dependence between resampling runs was taken into account. The Wilcoxon test, which ignores the overlap between training sets and is known to be overconfident (Nadeau and Bengio, 2003), did detect it, illustrating how much benchmark conclusions can depend on the statistical test. In practice, TabPFN required a GPU and yields a less transparent model, whereas AutoML-Multiverse selected simple models that can be inspected directly, and logistic regression ran in seconds on a standard computer. Foundation models are nevertheless useful as strong baselines that require no fine-tuning or hyperparameter tuning: when a simple model performs as well as TabPFN, as here, this suggests that it is not missing predictive information that a flexible, high-capacity model can extract from the same variables, although it does not show that the available predictive signal has been exhausted. Preprocessing choices may also matter. In preliminary analyses, in which race and ethnicity was entered as a single numeric code, among other differences in data preparation, the apparent advantage of TabPFN over the linear models was larger than in the final analysis. Although we did not isolate the effect of each change, this suggests that careful data preparation, such as appropriate encoding of categorical variables, can be as important as the choice of algorithm.

The overlap of errors suggests that performance may be limited more by the data and the outcome than by the choice of model. Because all models learn average patterns from the same variables, participants who are consistently misclassified may resemble the other class more than their own on these variables, implying a performance ceiling that no model could exceed without overfitting. Such errors could arise from noise in the outcome labels, from sampling biases or unmeasured confounding, or from the outcome definition itself: dichotomising the DSST at 44 assigns participants with very similar scores to different classes, and participants close to the threshold may be more difficult to classify, although we did not examine this directly. In addition, the DSST measures processing speed, attention and visuomotor coordination, and performance depends strongly on education and age (Jaeger, 2018). This is consistent with the dominance of education, age, poverty-to-income ratio and race and ethnicity in all three models. In NHANES, DSST scores in older adults differ markedly across educational and racial and ethnic groups (Brody et al., 2019). Differences in neuropsychological test performance across racial and ethnic groups are known to reflect differences in educational quality, literacy and other sociocultural factors rather than differences in underlying cognitive health (Manly, 2005). The importance of race and ethnicity should therefore not be interpreted as a biological effect; rather, a model trained to predict a fixed, unadjusted DSST threshold partly predicts sociodemographic disadvantage, with implications for fairness if such models were used for screening. Differences in how the models weighted the correlated red cell indices are expected and do not change the overall agreement on the main predictors.

This study has several limitations. All analyses used internal validation on a single cohort; although each model was evaluated on 100 held-out test sets, performance in other populations and settings remains to be established, and future work should investigate whether these findings hold in external cohorts, such as an earlier NHANES cycle (2001–2002). The data are cross-sectional and from the United States, and we did not use the NHANES survey weights, so the results describe the analysed sample rather than the US population. The outcome is a cut-off on a single cognitive test rather than a clinical diagnosis of mild cognitive impairment or dementia. The AutoML search compared pipelines using plain accuracy, as in the original implementation, whereas ensemble construction and the final evaluation used balanced accuracy; although the classes were nearly balanced (46.3% impaired), we did not test whether optimising balanced accuracy during the search would change the selected pipelines. In addition, the inputs were imputed and standardised before the search to ensure identical inputs for all models, which made the preprocessing options within the AutoML-Multiverse pipelines largely redundant; we therefore did not assess the contribution of its own preprocessing choices. The baselines used default hyperparameters; tuning them might have improved some models, although the similar performance and shared errors of the best models suggest that any further gains would be limited. Finally, feature importance was estimated with an approximate, permutation-based method in only three runs, chosen because AutoML-Multiverse selected logistic regression in them; these findings may therefore not generalise to other pipelines selected by AutoML-Multiverse, and attributions among correlated variables should be interpreted with caution.

In conclusion, for detecting DSST-defined cognitive impairment from routine clinical data, simple linear models matched a tabular foundation model, and an AutoML search over thousands of pipelines reached the same performance by selecting such models without an a priori choice of algorithm. AutoML-Multiverse, TabPFN and a linear support vector machine largely misclassified the same participants and relied on similar variables. Simple, transparent models should be evaluated as a baseline before adopting more complex methods, and agnostic approaches that compare many models can show where they agree and where they fail.

## Author Contributions

MC: data curation, investigation, methodology, software, formal analysis, validation, visualisation, writing – original draft, writing – review and editing. JHC: conceptualisation, methodology, supervision, writing – review and editing. DW: conceptualisation, methodology, supervision, writing – review and editing. RL: conceptualisation, methodology, writing – review and editing. MK: conceptualisation, methodology, supervision, writing – review and editing. All authors approved the submitted version.

## Acknowledgments

The authors used Claude (Anthropic; Opus 5.5) to assist with drafting and editing the manuscript text. The authors reviewed, verified and edited all output and take full responsibility for the content of this article.

## Data Availability Statement

The datasets analysed for this study are publicly available from the National Health and Nutrition Examination Survey (NHANES), National Center for Health Statistics (https://www.cdc.gov/nchs/nhanes). Code is available at https://github.com/ucl-autoML/AutoML.

