## Supplementary Tables S1-S2 for "Simple linear models match automated machine learning and a tabular foundation model for detecting cognitive impairment from routine clinical data"

### Supplementary Material


Cobo-Arróniz *et al.*


#### Supplementary Table S1. Predictor variables

Variables used as predictors ($n = 3{,}014$ participants). Missing values were imputed with the median of the training partition in each resampling run. Race and ethnicity was one-hot encoded (four indicator variables, non-Hispanic White as reference), giving 41 model inputs.

| Variable | NHANES code | Unit | Missing, $n$ (%) |
| --- | --- | --- | --- |
| *Demographic and socioeconomic* | | | |
| Age | RIDAGEYR | years | 0 (0.0) |
| Sex | RIAGENDR | male / female | 0 (0.0) |
| Race and ethnicity[a] | RIDRETH1 | 5 categories | 0 (0.0) |
| Education | DMDEDUC2 | 5 ordered levels | 3 (0.1) |
| Poverty-to-income ratio | INDFMPIR | ratio | 256 (8.5) |
| *Anthropometry* | | | |
| Body mass index | BMXBMI | $kg/m^2$ | 49 (1.6) |
| *Complete blood count* | | | |
| White blood cell count | LBXWBCSI | $10^3$ cells/$\mu$L | 106 (3.5) |
| Lymphocytes | LBXLYPCT | % | 112 (3.7) |
| Monocytes | LBXMOPCT | % | 112 (3.7) |
| Neutrophils | LBXNEPCT | % | 112 (3.7) |
| Red blood cell count | LBXRBCSI | $10^6$ cells/$\mu$L | 106 (3.5) |
| Haemoglobin | LBXHGB | g/dL | 106 (3.5) |
| Mean corpuscular volume | LBXMCVSI | fL | 106 (3.5) |
| Mean corpuscular haemoglobin concentration | LBXMC | g/dL | 106 (3.5) |
| Red cell distribution width | LBXRDW | % | 106 (3.5) |
| Platelet count | LBXPLTSI | $10^3$ cells/$\mu$L | 106 (3.5) |
| Mean platelet volume | LBXMPSI | fL | 106 (3.5) |
| *Standard biochemistry* | | | |
| Albumin | LBXSAL | g/dL | 176 (5.8) |
| Alkaline phosphatase | LBXSAPSI | IU/L | 177 (5.9) |
| Aspartate aminotransferase | LBXSASSI | U/L | 180 (6.0) |
| Alanine aminotransferase | LBXSATSI | U/L | 179 (5.9) |
| Blood urea nitrogen | LBXSBU | mg/dL | 177 (5.9) |
| Calcium | LBXSCA | mg/dL | 185 (6.1) |
| Creatinine | LBXSCR | mg/dL | 176 (5.8) |
| Glucose | LBXSGL | mg/dL | 176 (5.8) |
| Gamma-glutamyl transferase | LBXSGTSI | U/L | 177 (5.9) |
| Iron | LBXSIR | $\mu$g/dL | 185 (6.1) |
| Potassium | LBXSKSI | mmol/L | 178 (5.9) |
| Sodium | LBXSNASI | mmol/L | 177 (5.9) |
| Phosphorus | LBXSPH | mg/dL | 176 (5.8) |
| Total bilirubin | LBXSTB | mg/dL | 179 (5.9) |
| Total protein | LBXSTP | g/dL | 179 (5.9) |
| Uric acid | LBXSUA | mg/dL | 177 (5.9) |

| Variable | NHANES code | Unit | Missing, $n$ (%) |
| --- | --- | --- | ---: |
| Bicarbonate | LBXSC3SI | mmol/L | 177 (5.9) |
| Chloride | LBXSCLSI | mmol/L | 177 (5.9) |
| *Glycaemia and lipids* | | | |
| Glycated haemoglobin (HbA1c) | LBXGH | % | 112 (3.7) |
| HDL cholesterol | LBDHDD | mg/dL | 165 (5.5) |
| Total cholesterol | LBXTC | mg/dL | 165 (5.5) |

[a] Mexican American ($n = 263$), other Hispanic (306), non-Hispanic White (1,421), non-Hispanic Black (723), other race including multiracial (301).

#### Excluded variables

| Variable | NHANES code | Reason for exclusion |
| --- | --- | --- |
| Triglycerides | LBXTR | More than 40% missing (53%) |
| Vitamin B12 | LBXB12 | More than 40% missing (57%) |
| Serum osmolality | LBXSOSSI | Calculated from sodium, glucose and urea nitrogen |
| Globulin | LBXSGB | Total protein minus albumin |
| Total cholesterol (biochemistry panel) | LBXSCH | Duplicate of lipid-panel total cholesterol |
| Haematocrit | LBXHCT | Determined by haemoglobin and red cell indices |

### Supplementary Table S2. Balanced accuracy of all models

Balanced accuracy on the held-out test sets of 100 resampling runs with identical splits for all models. Differences are model minus AutoML-Multiverse (best individual pipeline refitted on the training-plus-validation set); positive values favour the model. $p$-values are two-sided, from the corrected resampled $t$-test (Nadeau and Bengio, 2003) and the Wilcoxon signed-rank test, adjusted with the Holm method where indicated.

| Model | Mean ± SD | Median | Diff. | $p$ ($t$) | $p$ ($t$, Holm) | $p$ (W, Holm) | Runs better |
| --- | --- | --- | --- | --- | --- | --- | --- |
| TabPFN | 0.763 ± 0.013 | 0.764 | +0.004 | 0.47 | 1.00 | 0.001 | 62/100 |
| Stacking (default models) | 0.761 ± 0.013 | 0.761 | +0.002 | 0.69 | 1.00 | 0.10 | 59/100 |
| Logistic regression | 0.761 ± 0.013 | 0.761 | +0.002 | 0.62 | 1.00 | 0.10 | 55/100 |
| LinearSVC | 0.760 ± 0.013 | 0.760 | +0.001 | 0.83 | 1.00 | 0.61 | 49/100 |
| **AutoML-Multiverse** | **0.759 ± 0.014** | **0.758** | — | — | — | — | — |
| AutoML-Multiverse (fold model) | 0.756 ± 0.015 | 0.754 | −0.003 | 0.46 | 1.00 | $<$0.001 | 32/100 |
| SVM (RBF kernel) | 0.755 ± 0.015 | 0.755 | −0.004 | 0.60 | 1.00 | 0.001 | 34/100 |
| Gradient boosting | 0.750 ± 0.012 | 0.749 | −0.009 | 0.15 | 1.00 | $<$0.001 | 18/100 |
| Extra trees | 0.744 ± 0.016 | 0.746 | −0.015 | 0.045 | 0.36 | $<$0.001 | 9/100 |
| AdaBoost | 0.742 ± 0.015 | 0.741 | −0.017 | 0.006 | 0.056 | $<$0.001 | 4/100 |
| Random forest | 0.737 ± 0.015 | 0.738 | −0.022 | 0.007 | 0.063 | $<$0.001 | 5/100 |
| XGBoost | 0.730 ± 0.013 | 0.731 | −0.028 | $<$0.001 | 0.006 | $<$0.001 | 3/100 |
| AutoML-Multiverse (stacked)[a] | 0.708 ± 0.016 | 0.707 | −0.052 | $<$0.001 | $<$0.001 | $<$0.001 | 0/99 |
| Multilayer perceptron | 0.694 ± 0.014 | 0.694 | −0.065 | $<$0.001 | $<$0.001 | $<$0.001 | 0/100 |
| $k$-nearest neighbours | 0.673 ± 0.015 | 0.674 | −0.086 | $<$0.001 | $<$0.001 | $<$0.001 | 0/100 |
| Gaussian naive Bayes | 0.670 ± 0.017 | 0.669 | −0.089 | $<$0.001 | $<$0.001 | $<$0.001 | 0/100 |
| Decision tree | 0.643 ± 0.017 | 0.641 | −0.116 | $<$0.001 | $<$0.001 | $<$0.001 | 0/100 |

[a] 99 runs; the stacked prediction failed in one run. $p$ ($t$): corrected resampled $t$-test, unadjusted; Holm: adjusted for 16 comparisons; W: Wilcoxon signed-rank test.
